# Proof-of-concept of a comprehensive facility-based lactation, feeding, kangaroo mother care, and hygiene support package for small vulnerable newborns and their mothers in India, Malawi and Tanzania

**DOI:** 10.64898/2026.12.28.26371641

**Authors:** Rana R. Mokhtar, Christopher R. Sudfeld, Tisungane Mvalo, Aarti Kumar, Karim P. Manji, Sarah S. Somji, Mohammed Bakari, John Phuka, Msandeni Chiume, Eddah Kafansiyanji, Anu Sharma, Shakal Narayan Singh, Shailendra Kumar Gautam, Kimberly L. Mansen, Kiersten Israel-Ballard, Raven Dunstan, Patrick Walker, Ki-Do Eum, Ilana G. Dzuba, Danielle E. Tuller, Katherine E.A. Semrau, Linda Vesel, LIFT-UP consortium

## Abstract

Small vulnerable newborns (SVNs), including preterm and/or low birthweight (LBW) infants, face elevated risks of mortality, poor growth, and adverse developmental outcomes. Although lactation support, feeding mother’s own milk (MOM), kangaroo mother care (KMC), and safe water, sanitation, and hygiene (WASH) practices are recommended in newborn care, evidence is limited on how to operationalize integrated feeding support packages in neonatal intensive care units in low- and middle-income countries. We conducted a proof-of-concept pilot study of the facility-based Feeding Support Package Plus (FSP+), a co-designed, standardized training and implementation package developed through the Low Birthweight and Preterm Infant Feeding Trial and Supportive Care Package (LIFT-UP) study. FSP+ equips healthcare workers to support mother-SVN dyads and their families with lactation, MOM feeding, KMC, and safe hygiene practices.

The prospective pilot study was conducted at five public facilities in India, Malawi, and Tanzania. Outcomes were compared among mother-newborn dyads enrolled during the standard-of-care baseline phase and those in the pilot phase, when FSP+ was delivered by the clinical research team. FSP+ was delivered through structured counseling sessions from birth until facility discharge or day 14 of life, whichever came first. Outcomes were grouped into domains of earlier feeding and lactation, more feeding and lactation, better feeding and lactation, earlier and more skin-to-skin care/KMC, maternal mental health, and additional implementation outcomes. To compare outcomes between baseline and pilot, generalized estimating equations were used adjusting for maternal age and education and accounting for clustering by site.

A total of 170 infants were enrolled (85 baseline; 85 pilot). Early initiation of breast milk feeding within one hour of birth increased from 12.9% at baseline to 35.3% during the pilot phase (adjusted risk ratio(RR): 2.8, p=0.002). Early maternal breast stimulation (first milk expression or infant placement at the breast within one hour of birth) increased from 12.9% to 44.7% (adjusted RR: 3.4, p<0.001). Mean breast milk feeding sessions (direct or expressed feeding sessions) increased from 4.0 to 4.6 sessions/day (adjusted mean difference(MD): 1.4, p=0.009), while mean milk expression increased from 1.5 to 2.1 sessions/day (adjusted MD: 0.59, p=0.004). Any skin-to-skin care increased from 42.4% to 63.5% (adjusted RR: 1.5, p=0.02). Breastfeeding self-efficacy scores improved during the pilot phase (adjusted MD: 4.8, p=0.04), and management of breastfeeding and lactation difficulties increased from 65.9% to 92.9% (adjusted RR: 1.4, p<0.001). Exclusive breast milk feeding (mother’s own milk, pasteurized donor human milk or informal human milk sharing) from birth to discharge increased from 35.8% to 53.6% (p=0.08).

The facility-based FSP+ showed improvements in early feeding practices and lactation outcomes among SVNs and their mothers over a short pilot period. Findings informed refinement of the FSP+ before evaluation under routine implementation conditions where the package was delivered by healthcare providers in a subsequent phase of the LIFT-UP study.

## Introduction

Each year, more than 2 million newborns die before reaching 28 days of life, with the highest burden concentrated in sub-Saharan Africa and South Asia [1,2]. Preterm (<37 weeks of gestation), low birthweight (LBW; birthweight <2500 g), and/or small-for-gestational-age (SGA; birthweight below the 10th percentile for gestational age) infants, often referred to as small vulnerable newborns (SVNs), are at elevated risk of mortality, growth deficits, and neurodevelopmental delays [3,4]. Improving outcomes in this population is a critical public health priority and can be achieved through implementation and scale-up of evidence-based interventions [5].

Ensuring optimal feeding is crucial for SVNs. The World Health Organization (WHO) and the United Nations Children’s Fund (UNICEF) recommend exclusive breast milk feeding (EBF) until at least six months of age and identify mother’s own milk (MOM) as the first recommended feeding option for SVNs. MOM has well-established protective effects such as reducing mortality, necrotizing enterocolitis, sepsis, and other morbidities while simultaneously supporting growth and neurodevelopment [6]. However, achieving optimal feeding among SVNs remains challenging. SVNs often have an immature gastrointestinal tract, feeding intolerance, difficulty coordinating sucking and swallowing, and rapid fatigue during feeding [7]. Many are unable to effectively breastfeed directly and require expressed breast milk or alternative feeding methods. At the same time, mothers may receive limited support to begin lactation, express milk early and regularly, particularly when mothers are separated from their newborns. Beyond meeting the newborn’s immediate feeding needs, early and sustained lactation support is essential for establishing and maintaining maternal milk supply, even when newborns are not yet able to receive or tolerate full enteral feeds. These challenges highlight the importance of lactation support coupled with feeding counseling to help mothers initiate and maintain MOM feeding.

Lactation support and feeding counseling for mothers of SVNs are critical in promoting lactogenesis, improving breastfeeding frequency and quality during and after the newborn period [8,9]. Also, lactation support positively impacts maternal mental health among caregivers of infants admitted to the NICU [10,11]. Kangaroo mother care (KMC) and safe water, sanitation and hygiene (WASH) practices are also central to breastfeeding success. Early and sustained KMC not only reduces mortality but also promotes breastfeeding success [12-14]. Handwashing, hygienic handling, cleaning, and storage of feeding supplies are essential for minimizing infection risk during breast milk expression and feeding [15].

Global recommendations emphasize the importance of lactation support and optimal feeding practices for SVNs. In NICU settings in LMICs, there is limited evidence on how to put these recommendations into practice and limited operational guidance on delivering structured, high-quality lactation and feeding support tailored to the needs of SVNs and their families. Our previous work in India, Malawi and Tanzania identified a need for lactation and feeding support and counseling for mothers of moderately LBW infants given the lack of universal provision of this support and a gap in optimal feeding practices (16,17). Although exclusive breastfeeding (EBF) rates were high, lactation and feeding support varied across facilities, and access to alternative feeding methods was limited.

To address these gaps, the Low Birthweight and Preterm Infant Feeding Trial and Supportive Care Package (LIFT-UP) study consortium, together with country-based stakeholders, developed the facility-based Feeding Support Package Plus (FSP+). The FSP+ is a co-designed, standardized training curriculum and lactation support intervention aimed at improving lactation and feeding practices among SVNs and their mothers. The package supports earlier initiation of lactation and MOM feeding, helps mothers establish and maintain their milk supply, facilitates KMC, and reinforces safe WASH practices. The aim of this proof-of-concept pilot study was to assess the delivery of the facility-based FSP+ by clinical research staff to SVNs and their mothers from birth to discharge across sites in India, Malawi, and Tanzania. The findings from this pilot study were intended to inform future implementation of the package by healthcare providers as part of routine care.

## Materials and Methods

### Study design

This proof-of-concept pilot study was conducted in India, Malawi, and Tanzania as part of the larger multi-site, multi-country, mixed-methods LIFT-UP study. This paper reports on the baseline and pilot phases of LIFT-UP. During the baseline phase, which occurred prior to the introduction of the package, facilities provided standard of care (no FSP+ delivery). During the pilot phase, clinical research staff delivered the FSP+ to SVNs and their mothers in order to assess if the package is successful in improving feeding and lactation outcomes prior to broader implementation [18].

Following co-design of the FSP+, trained clinical research staff with dedicated time delivered the package alongside routine care to SVNs and their mothers during the proof-of-concept pilot phase. This staffing model allowed the team to assess how the package could be delivered under supported conditions and examine whether the targeted lactation and newborn feeding practices differed from those observed during baseline standard of care. The pilot provided an initial assessment of package delivery and the practices it was designed to change, which informed the subsequent adaptive implementation phase. In that phase, facility healthcare providers delivered FSP+ as part of routine care, and the study examined how different approaches to training and ongoing support could support delivery within existing clinical workflows. The development of FSP+ and the results of the adaptive implementation phase will be published separately.

We used a prospective cohort design to compare lactation and feeding practices and related behavioral outcomes between the two phases. Data were collected daily from enrollment until facility discharge or 14 days of age, whichever occurred first. Infants were enrolled within 24-48 hours of birth. A qualitative component exploring the feasibility and acceptability of the provision and receipt of the FSP+ was also completed and those findings will be published separately.

### Study setting

Sites were selected following a facility needs assessment that considered patient volume, clinical capacity, infrastructure, and readiness to implement the FSP+. This assessment included a review of NICU services, availability of WASH infrastructure, and reliability of electricity [18]. Five public facilities in urban centers, across three countries, including three tertiary hospitals in India, one tertiary hospital in Tanzania and one secondary-level hospital in Malawi, were selected.

### Study population

Eligible participants were mother-newborn dyads with a preterm and/or LBW inborn infant admitted to the NICU within 24 hours of birth and enrolled into the study within 48 hours of birth. Mothers were required to be of the age of majority (≥18 years in India and Tanzania; or ≥16 years and married for Malawi), and able and willing to provide informed consent. Infants were excluded if they were out-born, had congenital anomalies or abnormalities (e.g., cleft lip or palate) that affected feeding or interfered with placement of a nasogastric or orogastric feeding tube, congenital TORCH infections (toxoplasmosis, syphilis, hepatitis B, rubella, cytomegalovirus, and herpes simplex virus), trisomy 21, congenital cardiac defects, neural tube defects, and gastrointestinal anomalies. Infants with severe birth asphyxia or with unknown date of birth or gestational age were also excluded.

### Recruitment, sampling, and consent

Clinical research staff notified study teams of eligible births, and study staff also reviewed NICU admission registers to identify potentially eligible infants. In instances where multiple eligible infants were identified on the same day, a random selection process was used to determine which infants would be selected to assess eligibility. This approach was implemented to minimize selection bias and ensure that clinical research staff did not preferentially select participants. Mothers of selected infants were approached by trained clinical research staff, screened for eligibility, and invited to participate. Written informed consent was obtained using locally approved consent forms available in relevant local languages. Enrollment took place for baseline between May 8, 2024 to July 29, 2024 and for the pilot phase between August 12, 2024 to October 6, 2024.

### Description of intervention

The LIFT-UP consortium, a large multi-country consortium led by Ariadne Labs, co-developed the FSP+ by drawing on the expertise of neonatologists, pediatricians, obstetricians, nurses, lactation specialists, nutritionists, KMC and WASH specialists, epidemiologists, implementation scientists, human-centered design specialists, monitoring and evaluation specialists, project managers, and country implementation teams in India, Malawi and Tanzania.

Initial workshops used human-centered co-design methods facilitated by PATH. The consortium drew on these workshops and feedback from its members to develop the standardized training materials and implementation tools used in the pilot.

The intervention aimed to promote earlier initiation of lactation and feeding with MOM, increase the frequency of milk expression and feeding, and improve the quality of support for lactation, MOM feeding, KMC practices and safe WASH behaviors.

We developed a conceptual framework to guide the design and evaluation of the FSP+, outlining the pathways through which structured feeding support is expected to influence feeding behaviors and downstream growth outcomes (**Figure 1**).

**Figure 1:**
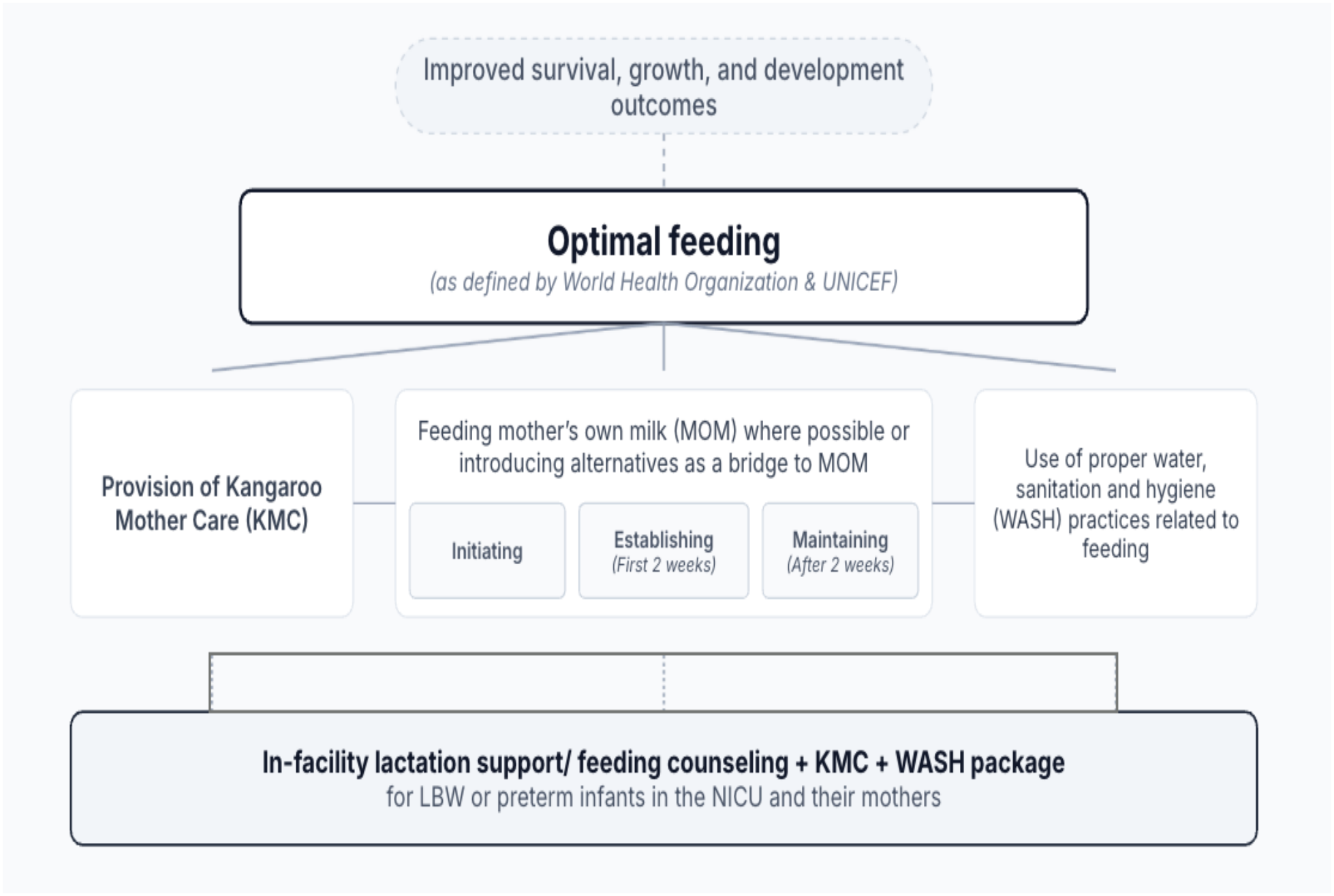
Conceptual framework.

The FSP+ consisted of a minimum of three structured sessions delivered from enrollment to facility discharge, or up to 14 days of life, and incorporated 12 milestones.

**Figure 2** summarizes the delivery of the FSP+ across three key timepoints during facility-based care (shortly after birth, throughout the NICU stay, and at discharge) and highlights the milestones covered at each session. Session 1 was delivered within one hour of birth and focused on initiation of lactation (milestone 1) and of KMC (milestone 2). During the NICU stay, session 2 was delivered the first time the mother visited the infant in the NICU and included (a) establishing lactation (milestone 3), (b) developing a facilitation plan to receive MOM in the NICU (milestone 4), (c) continued feeding (milestone 5), (d) growth monitoring (milestone 6), (e) transitioning to direct breastfeeding (milestone 7), (f) continuous KMC (milestone 8), (g) handwashing (milestone 9), (h) cleaning breast milk expression supplies (milestone 10), and (i) addressing feeding and lactation problems (milestone 11). Since session 2 had many components, these topics were delivered through repeated contacts during the infant’s hospitalization, with the number and timing of interactions tailored to clinical needs and the infant’s length of facility stay. These additional sessions were optional and not required as part of the minimum package. Session 3 was delivered at the time of discharge (milestone 12), which focused on the development of a discharge feeding and lactation plan, danger signs that signal the need to return to the facility, and scheduling of follow-up visits. During the pilot phase, the FSP+ was delivered by trained LIFT-UP clinical research staff under research-supported conditions to establish proof-of-concept and inform adaptation of the package prior to implementation by routine facility staff [18].

**Figure 2:**
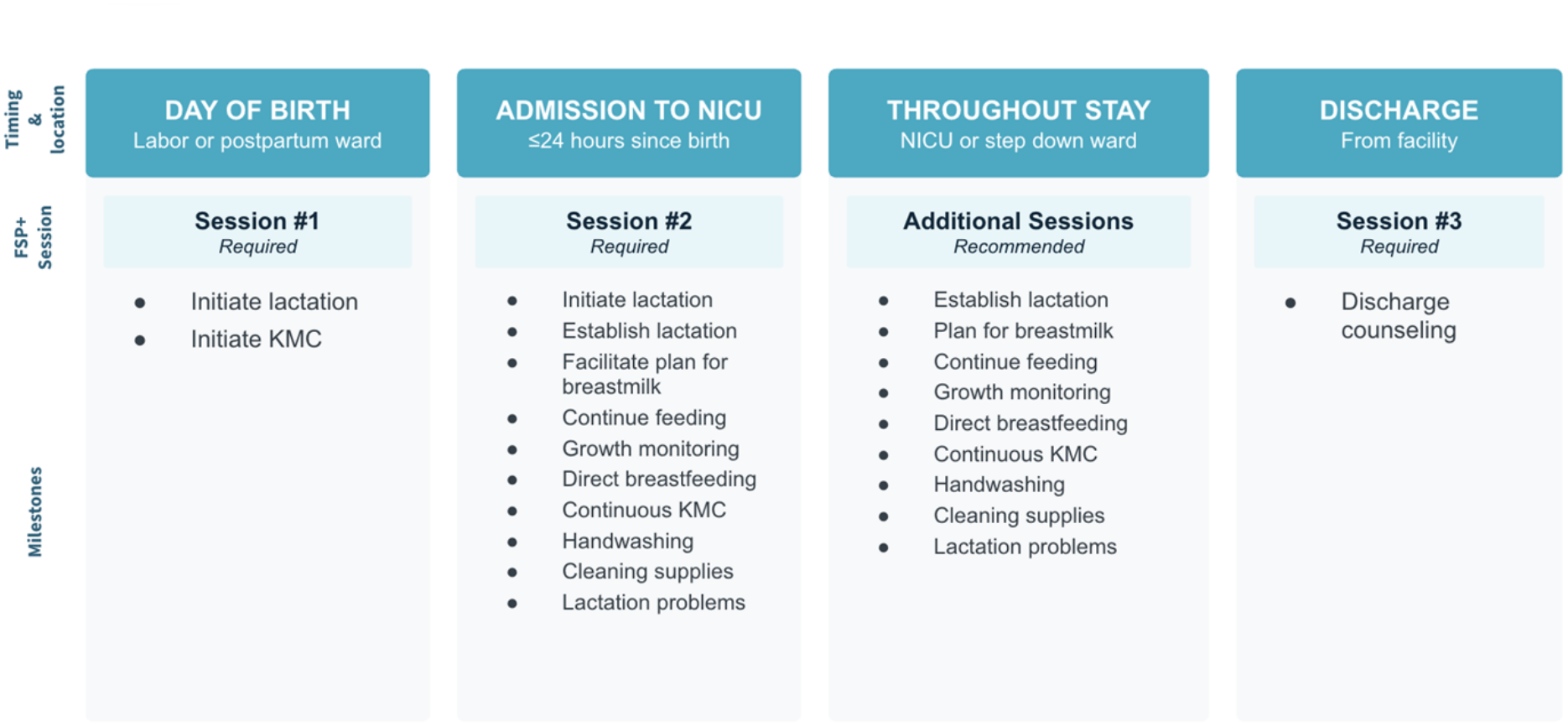
Schematic diagram of FSP+ implementation.

### Data collection

Baseline data collection occurred up to three months prior to the start of the pilot phase when FSP+ was introduced and delivered at each study facility. Pilot data collection occurred over two months while clinical research staff delivered the FSP+ in the same facilities where the baseline was conducted.

### Outcomes

Outcomes were defined *a priori* and organized into five domains reflecting the objectives of the FSP+. These domains were: earlier feeding and lactation, more feeding and lactation, better feeding and lactation experience, earlier and more skin-to-skin care/KMC, and maternal mental health and implementation outcomes. Outcomes were classified as primary or secondary and were measured prospectively using a combination of maternal report, direct observation, facility-based clinical record review, and serial weight measurements collected from enrollment until discharge or two weeks of age, whichever occurred first. Time to initiation outcomes were assessed until the first occurrence of the event or the end of follow-up, while selected maternal outcomes were assessed at discharge or the final follow-up visit. Detailed outcome definitions, measurement methods, and data sources are provided in **Supplemental Table S1**.

In the **earlier feeding and lactation domain**, the primary outcomes were early initiation of breast milk feeding (infant put to the breast within one hour of birth) and early initiation of maternal breast stimulation (first breast milk expression or first infant placement to the breast within one hour of birth), whichever occurred first. A secondary outcome in this domain was initiation of mother’s own milk feeding (direct or expressed mother’s own milk) following NICU admission. Initiation outcomes were assessed at enrollment and, if not yet initiated, daily until the first occurrence of the event or the end of follow-up.

In the **more feeding and lactation domain**, the primary outcomes were feeding frequency and milk expression frequency. Secondary outcomes included infant growth velocity and appropriate weight gain(>15 g/kg/day). Feeding and milk expression frequency were assessed daily using a 24-hour maternal recall, and infant growth outcomes were calculated using serial weight measurements collected throughout facility follow-up.

In the **better feeding and lactation experience domain**, the primary outcome was maternal breast milk feeding self-efficacy which was assessed using a modified 18-item Breastfeeding Self-Efficacy Scale-Short Form (BSES-SF). Infant breastfeeding competency was also assessed using the Preterm Infant Breastfeeding Behavior Scale (PIBBS). BSES-SF and PIBBS were assessed at discharge or the final follow-up visit. Detailed descriptions of the instruments, adaptations, and scoring methods are provided in **Supplemental Table S1**.

In the **earlier and more skin-to-skin care/KMC domain**, provision of skin-to-skin care and KMC were assessed using maternal reports of whether these were provided, time to first initiation of skin-to-skin care and, where available, duration of contact during the facility stay. Data on skin-to-skin care and breast milk feeding were analyzed to assess the level of KMC provision. Time to first skin-to-skin contact was assessed until initiation or the end of follow-up, while provision and duration of skin-to-skin care were assessed daily.

Additional outcomes in the improved **maternal mental health and implementation domain** included maternal well-being, assessed using the Edinburgh Postnatal Depression Scale (EPDS), a validated 10-item questionnaire designed to screen for depressive symptoms in the post-partum period [19]. Implementation outcomes included reach, defined as the proportion of eligible mother–newborn pairs who received the minimum package of care of FSP+. The EPDS was administered at discharge or the final follow-up visit.

### Covariates

Socio-economic status was assessed using the Demographic and Health Surveys (DHS) wealth index, which is constructed using principal components analysis applied to variables such as household assets (e.g. TV, bicycle, car), housing characteristics (e.g. floor, roof, wall materials), water source and sanitation facilities, electricity access and cooking fuel. Each household receives a composite score which is then used to rank households and divide them into wealth quintiles consistent with methods used in the DHS <u>[20,21]</u>. Adjusted models included maternal education and maternal age as covariates.

### Sample size/power

Approximately 160 mother-newborn dyads were targeted for enrollment, with 80 enrolled during baseline and 80 during the pilot phase. A sample size of 80 mother-newborn dyads each at baseline and pilot (∼160 total) provided 80% power (α=0.05) to detect meaningful improvements in key outcomes, including 25%-point increase in early initiation outcomes, an increase of one feeding milk expression session per 24 hour period, and a 0.5 standard deviation (SD) improvement in growth velocity. Additional details regarding sample size considerations are described in the published study protocol [18].

### Statistical analysis

Mother-newborn characteristics and study outcomes were summarized using descriptive statistics. Continuous variables were reported as means (SD) or medians (interquartile range (IQR)), and categorical variables as frequencies and percentages. Crude comparisons between baseline and pilot phases were evaluated using linear regression for continuous outcomes and logistic regression for binary outcomes. All models accounted for the study site (country level), and statistical significance was defined as p<0.05. All analyses were conducted using SAS software, version 9.4 (TS1M7) (SAS Institute Inc., Cary, NC, USA) [22].

To compare baseline and pilot phases and adjust for covariates, all regression models were fit using generalized estimating equations (GEE). For binary outcomes. including early initiation within one hour, first breast stimulation within one hour, EBF from birth to discharge, any skin-to-skin care, and counseling received, we used log binomial GEE models with an exchangeable correlation structure and results are presented as risk ratios (RRs) with 95% confidence intervals. For continuous outcomes, we fit GEE models with a normal distribution and identity link; results are presented as adjusted mean differences with 95% confidence intervals. Adjusted models included maternal education and maternal age as covariates. Primary models accounted for clustering at the country site level using an exchangeable working correlation structure, and adjusting models included maternal education and maternal age as covariates. Sensitivity analyses accounted for clustering at the maternal level to account for multiple births when the models converged.

### Ethical approval

Ethical approval was obtained from 10 ethics committees and institutional review boards across four countries: (1) Muhimbili University of Health and Allied Sciences (MUHAS), Tanzania; (2) National Institute of Medical Research (NIMR), Tanzania; (3) Bwaila District Hospital Research Committee, Malawi; (4) National Health Sciences Research Committee, Malawi; (5) Community Empowerment Lab (CEL), India; (6) Health Ministry’s Screening Committee (HMSC), India; (7) Ganesh Shankar Vidyarthi Memorial Medical College, India; (8) King George’s Medical University, India; (9) Institute of Medical Sciences, Banaras Hindu University, India; and (10) Harvard T.H. Chan School of Public Health (HSPH), United States (IRB23-0273). Written informed consent was obtained from participating mothers or legal guardians prior to enrollment. The study was registered at <u>ClinicalTrials.gov</u> <u>(NCT06390943</u>) and the <u>Clinical Trials Registry-India</u> (CTRI/2024/04/065188), registered on 2024-04-04..

## Results

### Participant flow

A total of 185 infants were screened for eligibility across baseline (n=93) and pilot (n=92) phases **(Figure 3**). At baseline, 85 infants were enrolled, including 43 in India, 22 in Malawi and 20 in Tanzania. During the pilot phase, 85 infants were enrolled, including 42 in India, 20 in Malawi, and 23 in Tanzania. During follow-up, three infants were withdrawn and seven died in the baseline phase, resulting in 75 infants completing follow-up. In the pilot phase, one infant was withdrawn and ten died with 74 infants completing follow-up.

**Figure 3.**
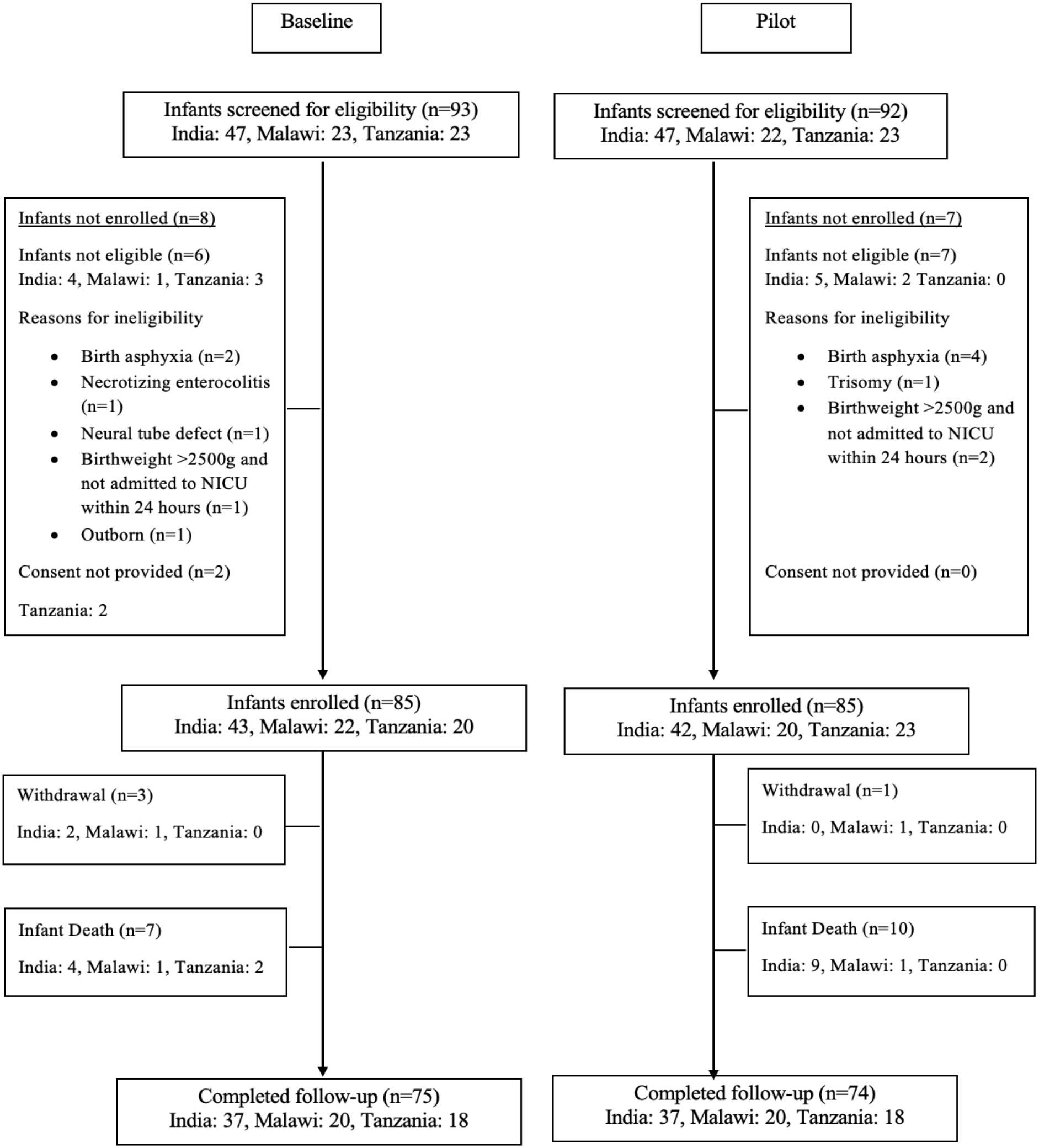
Consort diagram of infants in the baseline and pilot cohorts.

### Participant characteristics

A total of 170 infants were included across baseline (n=85) and pilot (n=85) phases. Overall, infant and maternal characteristics were similar between phases **(Table 1)**. Infants were on average 1800g and 34 weeks’ gestation. The median length of stay was slightly longer during baseline compared to pilot (BL vs. pilot: 5.5 vs. 3.9 days). Delivery mode differed across sites, with an overall higher prevalence of vaginal deliveries during the pilot phase (BL vs. pilot: 56.5% vs. 71.4%). Maternal characteristics were also comparable between baseline and pilot. Mean maternal age was similar (BL: 25.4 years vs. pilot: 27.0 years). Multiple births were common with twins accounting for approximately 22-26% of deliveries across phases. Detailed baseline characteristics by site are provided in **Table 1**.

**Table 1.** Baseline characteristics of low birthweight (<2500 g) and/or preterm(<37 weeks gestation) infants and their mothers at baseline and pilot phases, by site and pooled.

|  | **India** |  | **Malawi** |  | **Tanzania** |  | **Pooled** |  |
|  | **BL** | **Pilot** | **BL** | **Pilot** | **BL** | **Pilot** | **BL** | **Pilot** |
|---|---|---|---|---|---|---|---|---|
| **Infant characteristics** | **N=43** | **N=42** | **N=22** | **N=20** | **N=20** | **N=23** | **N=85** | **N=85** |
| **Male n (%)** | 26 (60.5) | 20 (47.6) | 13 (59.1) | 8 (40.0) | 9 (45.0) | 11 (47.8) | 48 (56.5) | 39 (45.9) |
| **Birthweight mean (SD)** | 1649 (501) | 1672 (512) | 2054 (250) | 2006 (221) | 1795 (316) | 1970 (336) | 1788 (438) | 1827 (443) |
| **Gestational age (weeks) mean (SD)** | 33.7 (3.9) | 32.7 (3.3) | 37.1 (2.8) | 36.0 (2.9 | 35.3 (1.8) | 36.9 (1.5) | 34.9 (3.5) | 34.6 (3.4) |
| **Preterm n (%)** | 34 (79.1) | 39 (92.9) | 11 (50.0) | 12 (60.0) | 17 (85.0) | 11 (47.8) | 62 (72.9) | 62 (72.9) |
| **Vaginal delivery n (%)** | 15 (34.9) | 32 (76.2) | 19 (86.4) | 18 (90.0) | 14 (70.0) | 10 (43.5) | 48 (56.5) | 60 (71.4) |
| **Singleton n (%)** | 33 (76.7) | 28 (66.7) | 17 (77.3) | 18 (90.0) | 16 (80.0) | 17 (73.9) | 66 (77.6) | 63 (74.1) |
| **Multiple n (%)** | 10 (23.3) | 14 (33.3) | 5 (22.7) | 2 (10.0) | 4 (20.0) | 6 (26.1) | 19 (22.4) | 22 (25.9) |
| **Length of stay (days) median (IQR)** | 7.5 (11.6) | 5.7 (11.9) | 1.7 (3.3) | 1.6 (0.97) | 3.2 (7.1) | 3.9 (5.2) | 5.5 (12.7) | 3.9 (8.1) |
| **Maternal characteristics** | **N=38** | **N=34** | **N=20** | **N=20** | **N=18** | **N=20** | **N=76** | **N=74** |
| **Maternal age mean (SD)** | 26.0 (4.5) | 28.1 (6.1) | 24.5 (6.3) | 25.3 (6.6) | 25.2 (6.2) | 26.4 (5.9) | 25.4 (5.4) | 26.9 (6.2) |
| **Maternal education n (%)** |  |  |  |  |  |  |  |  |
| **No formal education** | 6 (15.8) | 3 (8.8) | 0 | 0 | 1 (5.6) | 0 (0) | 7 (9.2) | 3 (4.1) |
| **Primary** | 9 (23.7) | 9 (26.5) | 15 (75.0) | 11 (55.0) | 11 (61.1) | 8 (40.0) | 35 (46.1) | 28 (37.8) |
| **Secondary** | 6 (15.8) | 10 (29.4) | 5 (25.0) | 8 (40.0) | 5 (27.8) | 10 (50.0) | 16 (21.0) | 28 (37.8) |
| **Post-secondary** | 17 (44.7) | 12 (35.3) | 0 (0) | 1 (5.0) | 1 (5.6) | 2 (10.0) | 18 (23.7) | 15 (20.3) |
| **Urban/peri-urban residence n (%)** | 21 (55.3) | 14 (41.2) | 17 (85.0) | 18 (90.0) | 18 (100.0) | 20 (100.0) | 56 (73.7) | 52 (70.3) |
| **Rural residence n (%)** | 17 (44.7) | 20 (58.8) | 3 (15.0) | 2 (10.0) | 0<br>(0) | 0<br>(0) | 20 (26.3) | 22 (29.7) |

BL: Baseline

### Earlier feeding and lactation

Early feeding outcomes improved during the pilot phase compared with baseline (**Table 2**). Initiation of breastfeeding within one hour of birth increased from 12.9% at baseline to 35.3% during the pilot, corresponding to a nearly threefold higher likelihood of early initiation (RR: 2.8, 95% CI: 1.5 to 5.2; p=0.002). Early initiation of first breast stimulation also improved substantially, increasing from 12.9% to 44.7% (RR: 3.4, 95% CI: 1.9 to 6.3; p<0.001). Pooled mean time from birth to first breastfeeding decreased from 6.0 hours at baseline to 2.2 hours during the pilot phase. However, mean time to first breast milk feeding after NICU admission did not change between the pilot and baseline (5.0 vs. 5.3 hours; MD: -1.1, 95% CI: -3.3 to 1.1; p=0.34).

**Table 2.** Early feeding outcomes at baseline and pilot phase.

| **Indicator** | **N** | **Baseline (N=85)<br>n (%) or Mean (SD)** | **N** | **Pilot (N=85)<br>n (%) or Mean (SD)** | **N** | **RR/Beta** | **95% CI** | **p-value** |
|---|---|---|---|---|---|---|---|---|
| Early initiation of breast milk feeding (within 1 hour of birth) (infant level) | 85 | 11 (12.9) | 85 | 30 (35.3) | 85 | 2.8 | 1.5, 5.2 | **0.002** |
| Early initiation of maternal breast stimulation via milk expression or baby put to breast (within 1 hour of birth) (infant level) | 85 | 11 (12.9) | 85 | 38 (44.7) | 85 | 3.4 | 1.9, 6.3 | **<0.001** |
| Mean hours to breast milk feeding initiation after birth (infant level) | 85 | 6.0 (6.0) | 85 | 2.2 (3.7) | 85 | -3.8 | -5.3, -2.3 | **0.001** |
| Mean hours to first milk expression* (infant level) |  | 7.9 (8.8) |  | 3.6 (3.7) |  | -4.3 | -8.9, 0.2 | 0.061 |
| Mean hours to initiate breast milk feeding after NICU admission (infant level) | 27 | 5.3 (4.7) | 45 | 4.8 (5.6) | 27 | -1.1 | -3.3, 1.1 | 0.34 |

\*Footnote: Analysis includes infants with available data on time to first milk expression (baseline, n=10; pilot, n=21)

Site-level patterns were generally consistent with pooled findings, with improvements in both India and Malawi for early initiation outcomes and smaller absolute gains in Tanzania, although baseline frequencies were low across all sites (**Supplemental Table S2**).

### More feeding and lactation

Indicators of feeding frequency also improved during the pilot phase. The mean number of breastfeeding sessions measured at enrollment increased from 4.0 sessions per day at baseline to 4.6 sessions per day during the pilot phase (MD: 1.4, 95% CI 0.36 to 2.5; p=0.009) (**Table 3**). The mean number of breast milk expression sessions measured throughout follow-up increased from 1.5 to 2.1 sessions per day (MD: 0.59, 95% CI 0.19 to 1.0; p=0.004). Site specific differences are observed for some feeding and lactation outcomes (**Supplemental Table S3)**.

**Table 3.** More feeding and lactation outcomes at baseline and pilot phases.

|  | **Baseline** |  | **Pilot** |  | **Mean difference or RR** |  |  |  |
| **Indicator** | **N** | **Mean (SD), Range<br>n (%)** | **N** | **Mean (SD), Range<br>n (%)** | **N** | **RR / β** | **95% CI** | **p-value** |
|---|---|---|---|---|---|---|---|---|
| Mean number of breastfeeding sessions measured at enrollment in a 24 hour period (infant level) | 81 | 4.0 (3.1),<br>1.0 - 12.0 | 83 | 4.6 (4.0)<br>1.0 - 18.0 | 81 | 1.4 | 0.36, 2.5 | **0.009** |
| *Mean number of breast milk expression sessions per 24 hours, assessed daily throughout follow-up (mother level) | 76 | 1.5 (2.3),<br>0 - 8.9 | 74 | 2.1 (2.1),<br>0 - 8.9 | 74 | 0.59 | 0.19, 1.0 | **0.004** |
| **Exclusive breast milk feeding from birth to discharge, n (%) (infant level) | 81 | 29/81 (35.8) | 84 | 45/84 (53.6) | 81 | 1.5 | 1.0, 2.3 | 0.08 |
| Mean skin-to-skin care duration (at enrollment or within 24 hour follow-up period) (infant level) | 85 | 1.5 (4.0),<br>0 - 30.0 | 85 | 2.2 (2.9),<br>0 - 14.4 | 85 | 0.7 | -0.4, 2.0 | 0.19 |

Footnote:
\*Mother-level analysis: Adjusting for maternal education and age while clustering by site
\*\*EBF data were unavailable for five infants; four at baseline (one infant death, one study withdrawal, and two with missing EBF data despite documented discharge) and one during the pilot phase (infant death). Exclusive breastfeeding can be either direct breastfeeding or expressed mother’s own milk. Infants were EBF if they received only human milk (MOM (direct or expressed), PDHM, informal milk sharing) during the previous 24 hours with no other liquids or foods except for oral rehydration solution, vitamins, minerals or medicines.
Abbreviations: RR, risk ration; β, adjusted mean differenced; SD, standard deviation; CI, confidence interval

Other indicators of showed more modest improvements. Exclusive breast milk feeding from birth to discharge increased from 35.8% at baseline to 53.6% during the pilot phase, corresponding to a 50% relative increase, although this did not meet conventional thresholds for statistical significance (RR 1.5, 95% CI: 1.0 to 2.3; p=0.08).

### Better feeding and lactation experience

Among mothers with available data who completed the discharge visit, the modified breastfeeding self-efficacy scores were higher during the pilot phase than at baseline. Mean scores increased from 74.6 to 78.8; this difference remained significant after adjustment for maternal education and age with clustering by site (MD: 4.8, 95% CI: 0.29 to 9.4; p=0.04) (Table 4).

**Table 4.** Better feeding outcomes at baseline and pilot phases.

|  | **Baseline** |  | **Pilot** |  | **Mean difference or RR** |  |  |  |
|---|---|---|---|---|---|---|---|---|
| **Indicator** | **N** | **Mean (SD), Range<br>n (%)** | **N** | **Mean (SD), Range<br>n (%)** | **N** | **RR / β** | **95% CI** | **p-value** |
| Management of breastfeeding and lactation difficulties (infant level) | 85 | 56 (65.9%) | 85 | 79 (92.9%) | 85 | 1.4 | 1.2, 1.6 | **<0.001** |
| *Mean maternal breast milk feeding self-efficacy score (mother level) | 41 | 74.6 (10.7), 52.0 - 90.0 | 57 | 78.8 (8.2), 58.0 - 90.0 | 41 | 4.8 | 0.29, 9.4 | **0.04** |
| Mean weight velocity to discharge (g/kg/day)<br>(infant level) | 71 | -8.9 (16.7), -82.1, 37.0 | 70 | -8.8 (17.5), -82.1, 12.3 | 70 | -1.6 | -7.9, 4.6 | 0.60 |
| Mean PIBBS score at last visit<br>Mean (SD) | 43 | 12.5 (3.4), 2.0 - 19.0 | 58 | 13.2 (2.6), 7.0 - 17.0 | 43 | 0.39 | -0.81, 1.6 | 0.50 |

\*Mother-level analysis: Adjusting for maternal education and age while clustering by site
\*\*modified BSES-SF scores were available for 41 of 76 mothers at baseline and 57 of 74 mothers during the pilot phase. BSES-SF score missing due to death, withdrawal, missed discharge visit or incomplete data entry.
Abbreviations: RR, risk ration; β, adjusted mean differenced; SD, standard deviation; CI, confidence interval

Infant feeding competency at the last visit, measured using the PIBBS score, was similar across phases, with mean scores of 12.5 at baseline and 13.2 during the pilot phase (MD: 0.39, 95% CI: -0.81 to 1.6; p=0.5) (Table 4).

Daily feeding patterns also differed between baseline and pilot phases (**Figure 4)**. Mothers own milk (MOM) feeding was higher during the pilot Among infants with classifiable feeding data, exclusive human milk feeding was higher during the pilot phase than at baseline at enrollment (BL vs pilot: 30% vs. 50.0%). Exclusive human milk feeding was also higher during the pilot phase than at baseline on day 0 (BL vs. pilot: 31.8% vs. 68.9%) and day 3 (BL vs. pilot: 55.1% vs 82.6%). Formula-only feeding on day 0 was lower during the pilot phase (BL vs. pilot: 19.7% vs 1.4%), as was the proportion of infants who had not received enteral feeds (BL vs. pilot: 43.9% vs. 27.0%).

**Figure 4:**
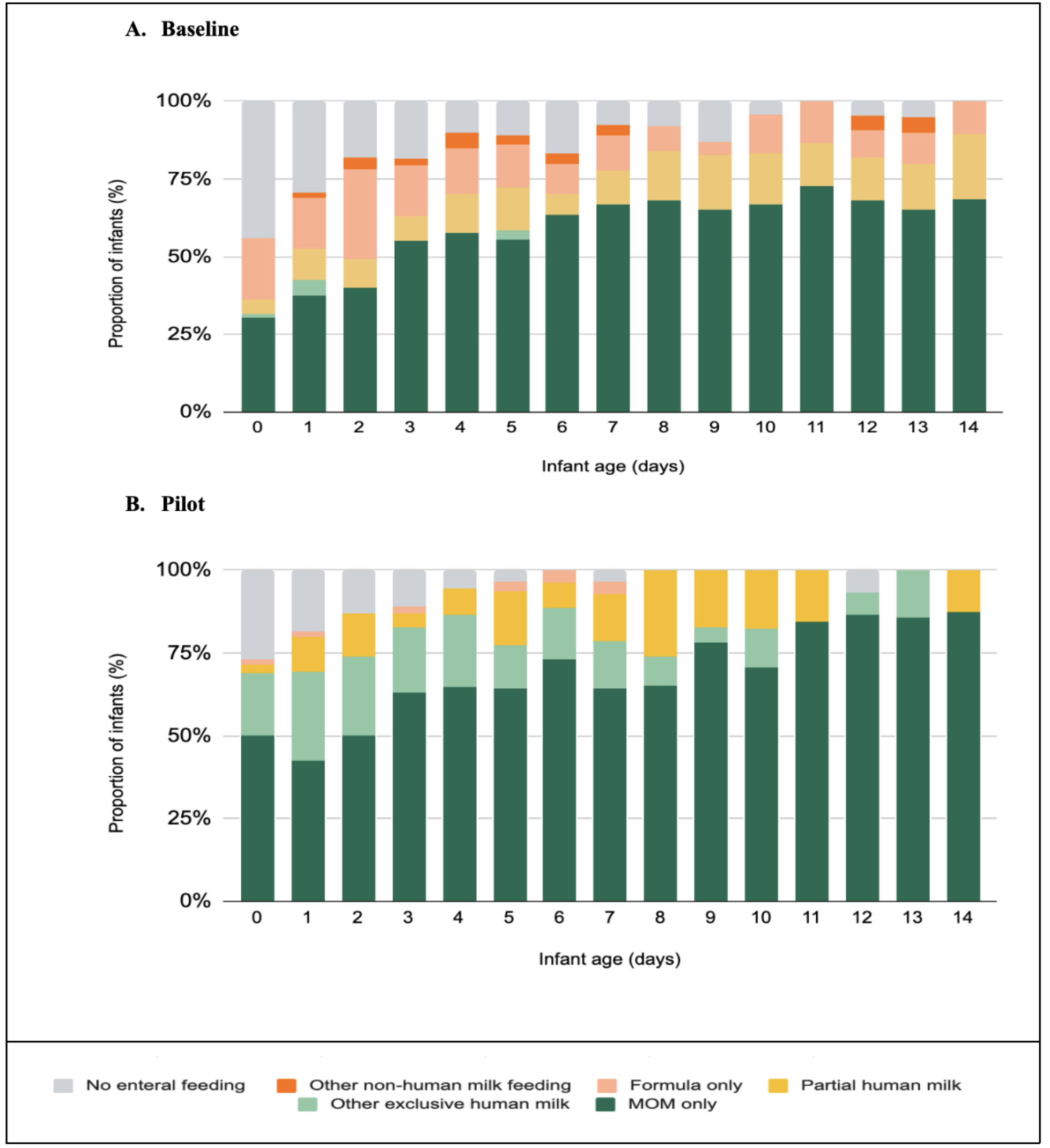
Distribution of infant feeding types during the first 14 days of life in the baseline (panel A) and FSP+ pilot (panel B) phases.

### Earlier and more skin-to-skin care and KMC

Skin-to-skin care improved during the pilot phase. Any skin-to-skin care increased from 42.4% to 63.5%; any KMC similarly increased from 34.1% to 58.8% (**Figure 5**). Prolonged KMC increased from 7.1% to 15.3% although this difference was not statistically significant. Site-specific analyses showed increases in the proportion of infants receiving skin-to-skin care and KMC across all three sites, with the largest absolute increases in India (**Supplemental Table S4**). No infants across all three sites in either phase achieved early and prolonged KMC according to the WHO-aligned definition (**Supplemental Table S4**).

**Figure 5.**
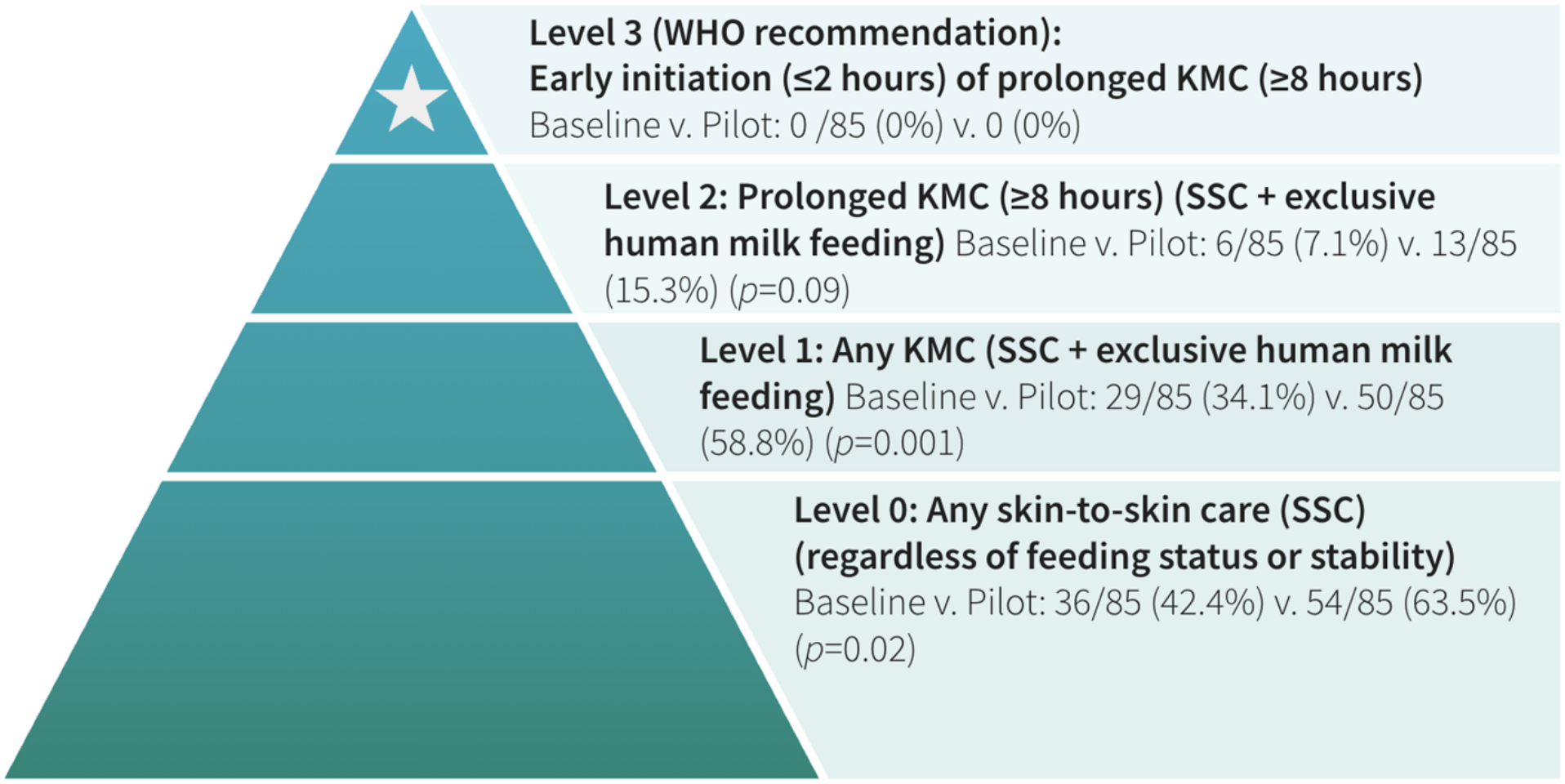
Skin-to-skin care and KMC in baseline and pilot.

### Additional maternal mental health and implementation outcomes

Receipt of the minimum FSP+ package increased from 21.2% at baseline to 97.6% during the pilot phase (adjusted RR: 4.3, 95% CI: 2.3–8.1; p<0.001). The mean number of milestones achieved increased from 7.0 to 10.7 (adjusted MD: 3.5, 95% CI: 3.1–4.0; p<0.001). Among mothers with available EPDS data, mean scores were lower during the pilot phase than at baseline (5.9 vs. 7.7; adjusted MD: -2.1, 95% CI: -2.7 to -1.5; p<0.001). The proportion of mothers with possible depressive symptoms (EPDS ≥11) decreased from 29.5% to 25.0%, although this difference was not statistically significant (adjusted RR: 0.84, 95% CI: 0.60–1.17; p=0.304) (**Table 5**).

**Table 5:** Maternal mental health and implementation outcomes during the baseline and pilot phase.

|  | **Baseline** |  | **Pilot** |  | **Mean difference or RR** |  |  |  |
| **Indicator** | **N** | **Mean (SD), Range or<br>n (%)** | **N** | **Mean (SD), Range or<br>n (%)** | **N** | **RR / β** | **95% CI** | **p-value** |
|---|---|---|---|---|---|---|---|---|
| Minimum FSP+ package received | 85 | 18 (21.2%) | 85 | 83 (97.6%) | 85 | 4.3 | 2.3,8.1 | **<0.001** |
| Mean number of milestones minimum package | 85 | 7.0 (2.1),<br>1.0 -10.0 | 85 | 10.7 (0.94),<br>8.0 -12.0 | 85 | 3.5 | 3.1, 4.0 | **<0.001** |
| Maternal depression scores (EPDS) | 61 | 7.7 (5.4),<br>0 - 22.0 | 64 | 5.9 (5.4),<br>0 - 18.0 | 61 | -2.1 | -2.7, -1.5 | **<0.001** |
| Possible depressive symptoms (EPDS score scoring ≥11) | 61 | 18 (29.5%) | 64 | 16 (25.0%) | 61 | 0.8 | 0.6, 1.2 | 0.30 |

Footnote:
\*All regression models adjusted for maternal age and education and accounted for clustering by country site (India, Malawi, and Tanzania)
\*\*The adjusted RR for receive of the minimum FSP+ package was estimated using modified Poisson regression with empirical standard errors because the adjusted log-binomial model did not converge
\*\*\*EPDS outcomes were analyzed at the maternal level, with each mother counted once regardless of multiple births. Analysis included mothers with available EPDS scores (61 at baseline and 64 during the pilot phase)
Abbreviations: EPDS, Edinburgh Postnatal Depression Scale; RR, risk ration; β, adjusted mean differenced; SD, standard deviation; CI, confidence interval

Across all three sites, the mean number of FSP+ milestones achieved increased during the pilot phase, and at least 95% of dyads received the minimum FSP+, compared with 11.6-40.9% at baseline (**Supplementary Table S5**). In addition, mean EPDS scores decreased across all three sites (**Supplementary Table S5**).

## Discussion

This multi-country pilot study demonstrated that the provision of the facility-based FSP+ by trained clinical research staff to a cohort of mother-SVN dyads in the NICU improved several early feeding and lactation behaviors that are central to the intervention’s theory of change, including early initiation of breast milk feeding, early initiation of maternal breast stimulation, feeding and milk expression frequency, skin-to-skin care, and maternal breastfeeding self-efficacy. The largest improvements occurred in behaviors directly targeted by the structured counseling and support. In contrast, outcomes requiring longer exposure, such as growth velocity, prolonged KMC and infant feeding competency demonstrated smaller or non-significant changes during the relatively short follow-up period. Improvements in EBF were encouraging in magnitude but did not reach statistical significance.

### Interpretation of results in the context of existing literature

The improvements in early initiation of breast milk feeding and breast stimulation are consistent with a growing body of evidence demonstrating that structured facility-based breastfeeding support improves breastfeeding initiation and maintenance among SVNs [8,9,23-26]. However, most previous interventions focused on single components of care. Our findings extend this literature by demonstrating that an integrated package can improve multiple feeding behaviors simultaneously across diverse LMIC NICUs.

The increase in early breast stimulation that we observed during the pilot phase is particularly encouraging given the association between delayed initiation of milk expression, delayed secretory activation, reduced maternal milk production, and reduced availability of MOM during NICU admission [27-32]. Despite these improvements during the pilot phase, early initiation and breastfeeding stimulation remained below universal coverage, highlighting persistent barriers and the need for continued optimization of feeding support strategies, provider training, and systems-level supports within NICUs. These findings reinforce the need for further refinement and evaluation of the FSP+ as delivery transitions from research-supported delivery to routine facility practice.

The concurrent improvements in infant feeding frequency and maternal milk expression sessions are particularly encouraging, as they suggest improvements in both infant feeding practices and maternal lactation behaviors. This is particularly important given that frequent breast stimulation and milk removal are essential for establishing and maintaining maternal milk supply, particularly among mothers separated from their infants when direct breastfeeding is not possible [33,34]. Previous studies have shown that lactation support, maternal counseling, and NICU feeding assistance can improve breast milk provision among preterm infants, although evidence from LMIC NICUs remains limited [35-37]. Our findings extend the evidence to diverse LMIC NICU settings.

Improvements in maternal breastfeeding self-efficacy are also noteworthy. Mothers of SVNs frequently experience stress, anxiety, and reduced confidence related to feeding challenges and prolonged hospitalization. Increased breastfeeding self-efficacy scores during the pilot phase suggest that mothers receiving FSP+ may have felt more supported and confident in their ability to provide breast milk to their infants. This finding is important because maternal self-efficacy has been associated with improved breastfeeding duration and continuation in prior studies [38,39]. Strengthening maternal confidence and supporting mothers’ active participation in their infants’ feeding and care also align with the broader principles of family-centered care in NICU settings.

In contrast, growth velocity and infant breastfeeding behavior, as assessed by PIBBS score, did not differ substantially between baseline and pilot phases. Several factors may explain these findings. First, many infants had relatively short facility stays, limiting exposure to the intervention and reducing the opportunity for measurable improvements in growth trajectories. Second, growth among preterm and/or LBW infants is influenced by numerous clinical and contextual factors beyond feeding support alone, including illness severity, prematurity-related complications, and availability of clinical nutrition support. Similar findings have been reported in other interventions where short-term feeding support alone had limited effects on growth outcomes [40]. Improvements in infant breastfeeding behavior may require longer periods of follow-up, given the influence of developmental maturity and clinical stability on breastfeeding skills.

Despite modest improvements in prolonged KMC, no infants in either phase achieved the WHO gold standard recommendation of immediate and prolonged KMC <u>(41,42</u>). The limited gains in KMC, even with delivery of the package by trained clinical research staff, suggest that broader facility-level barriers, such as maternal-newborn separation, space limitations, and existing NICU care practices, may constrain the provision of continuous KMC.

These persistent challenges can be related to early separation of mothers and infants, space limitations, and difficulties operationalizing continuous KMC within busy NICU settings <u>(12,43</u>). Similar challenges have been reported elsewhere, including national KMC scale-up efforts in Bangladesh, where substantial investments in training and program implementation were required before gradual improvements in KMC coverage were observed (<u>44</u>). Previous studies have also identified infrastructure limitations and maternal-newborn separation as barriers to KMC provision (<u>45</u>). These findings suggest that structured counseling and support alone may be insufficient to achieve optimal KMC practices without complementary facility-level changes.

#### Implications for feeding support among SVNs

This pilot study provides proof-of-concept evidence that structured feeding and lactation support interventions such as FSP+ can successfully improve key feeding behaviors across diverse LMIC NICU settings. Importantly, this FSP+ was delivered under research-supported conditions, meaning the package was delivered by dedicated, trained clinical research staff who were not responsible for routine clinical duties, allowing the package to be delivered under supported conditions before transition to routine facility practice. The observed improvements therefore provide evidence that the intervention components are capable of changing key feeding behaviors when delivered with strong implementation support.

Beyond evaluating potential effectiveness, the pilot informed refinement of counseling content, session structure, and delivery processes prior to the subsequent adaptive implementation phase of LIFT-UP.

#### Strengths and limitations

This study had several strengths. It was conducted across five public facilities in three countries with varied clinical settings, increasing the diversity of contexts represented and enhancing relevance to LMIC NICU settings. Data were collected prospectively and continuously from enrollment through discharge or 14 days of age, allowing measurement of early feeding processes that are often incompletely captured in routine records. The intervention itself was developed through a human-centered co-design process [18], increasing contextual relevance and feasibility while incorporating the perspectives of mothers, providers and other end users responsible for delivering the intervention, potentially improving provider ownership and acceptability of the package.

There are some limitations worth noting. First, sample size was modest, which limited precision for some outcomes and reduced power to detect changes in outcomes such as EBF. Several outcomes relied partly on maternal reports, which may be subject to recall or social desirability bias. Length of stay was relatively short in some facilities, reducing the duration of exposure to the intervention and limiting the ability to observe changes in growth and longer-term feeding outcomes. Maternal BSES-SF data and PIBBS were collected at the discharge visit, and the completeness of these data varied across study sites and phases, with greater missingness in India during the baseline phase, which may have affected the comparability of estimates across the study phases. Given the non-randomized baseline-pilot design, we cannot exclude the influence of temporal changes or residual confounding on the observed differences between phases. Finally, the pilot phase involved the delivery of the facility-based FSP+ by trained clinical research staff, and findings may not fully translate to routine implementation by facility personnel under real-world conditions.

## Conclusion

Overall, these findings suggest that the FSP+ holds promise for improving early feeding and lactation practices among mother-SVN dyads in LMIC NICUs. The pilot demonstrated notable improvements in early initiation of feeding and feeding frequency, as well as earlier initiation of breast stimulation and increased frequency of breast milk expression. These findings, alongside improvements in breastfeeding self-efficacy, are consistent with the underlying theory of change for the package. Importantly, these improvements were achieved over a relatively short pilot period, suggesting that structured and consistent feeding and lactation counseling and support can be feasibly delivered in resource-constrained settings, which in turn can help strengthen early feeding and lactation support for mother-SVN dyads during facility-based care.

Findings from this pilot were instrumental in demonstrating the feasibility of the package under research-supported delivery conditions, while also informing iterative refinement of intervention content, number of sessions, and delivery approaches prior to broader rollout. The positive changes observed during this pilot provide important support for continued uptake and evaluation of structured feeding and lactation support packages within routine NICU care in LMIC settings. Building on these findings, the subsequent phase of the LIFT-UP study evaluated the implementation of FSP+ over the course of a one-year period delivered by healthcare providers as part of routine care.

## Data Availability

1. The minimal data set and accompanying data dictionary will be made available at the Harvard Dataverse Repository at the time the manuscript is accepted for publication

## Acknowledgements

The authors extend their sincere gratitude to the mothers, newborns, and their families who participated in this study and whose contributions made this research possible. We thank the hospital leadership, clinicians, and other facility staff across all five study sites in India, Malawi, and Tanzania for their engagement, collaboration, and support. We gratefully acknowledge the data collectors and study teams for their dedication to conducting study activities. We also thank the LIFT-UP subject matter experts, Advisory Council, and Technical Advisory Group for their valuable expertise and guidance.

## Supporting information

**Supplemental Table S1: Outcome** definitions, measurement methods, and data sources

**Supplemental Table S2: Earlier fe**eding outcomes in baseline and pilot phases, by country and pooled

**Supplemental Table S3: Key feedi**ng, lactation and growth outcomes at baseline and pilot phases, by country (unadjusted)

**Supplemental Table S4: Skin-to-sk**in care and kangaroo mother care (KMC) by site (unadjusted)

**Supplemental Table S5: Maternal** mental health and implementation outcomes by country (unadjusted)

